# Factors influencing outbreak and routine vaccination in Nigeria: a qualitative comparative study of adult COVID-19 and childhood measles and malaria programs

**DOI:** 10.64898/2026.11.27.26369149

**Authors:** Abiola Ojumu, Anna C Seale, Olufunke Fayehun, Paramjit Gill

## Abstract

Evidence on factors influencing implementation and uptake of specific, less-established adult and childhood vaccination programs in LMICs, including Nigeria, is limited. We explored factors influencing implementation and uptake of COVID-19 vaccination for adults, and measles and malaria vaccination for children in Nigeria. We conducted eight focus group discussions and 53 interviews with 132 purposively selected participants across three Nigerian states. Data were analyzed using inductive thematic analysis and subsequently mapped to the socio-ecological model. Factors operated across individual, interpersonal, community, health-system, and policy levels. Some were crosscutting; others were program-specific. Health systems readiness for vaccine delivery and program adaptations influenced the implementation of adult and childhood vaccination. Adaptive service delivery and high-level political commitment shaped the COVID-19 vaccination effort. Vaccine-specific hesitancy emerged among individuals who vaccinated their children against measles but declined COVID-19 vaccination. Additional vaccination touchpoints posed challenges for childhood programs. For prospective malaria vaccination, participants anticipated caregiver interest alongside concerns about completing the dosing schedule.

Findings underscore the need to tailor communication and delivery strategies to vaccination programs and contexts. Shared implementation challenges suggest opportunities to strengthen delivery capabilities across routine and outbreak-response vaccination, without assuming that approaches effective for one program will be transferable without modification.

## 1. Introduction

Achieving and sustaining high, equitable vaccination coverage is crucial to maximising the impact of existing and new vaccines against vaccine-preventable diseases (Lindstrand et al., 2021). However, implementation and uptake challenges continue to affect vaccination programs in many low- and middle-income countries (LMICs). These challenges warrant attention in less-established vaccine programs previously defined as those offering newer antigens, covering new non-traditional vaccination cohorts, or facing persistent implementation or uptake challenges (Ojumu et al., 2026).

Nigeria presents an important setting for examining these challenges. The country carries a substantial burden of vaccine-preventable diseases, including measles and diphtheria. Outbreaks of infectious diseases such as Lassa fever are recurrent, and Nigeria has a high burden of endemic malaria (Abdulrasheed et al., 2023; Adesola et al., 2024; Asogun et al., 2025; Baptiste et al., 2021; Olumade et al., 2020; WHO, 2022). Despite national policies and strategies aimed at improving immunization coverage, achieving equitable access to vaccination across different population groups and geographical settings in Nigeria remains challenging. The Immunization Agenda 2030 (IA 2030) emphasizes the importance of country-led, context-specific approaches that respond to the needs of different populations and settings. Understanding the factors influencing vaccination implementation and uptake is therefore important for informing strategies consistent with the IA2030 priorities.

Nigeria’s immunization landscape includes programs that seek to reach different target populations using varying delivery strategies. The longstanding Expanded Program on Immunization (EPI) has primarily focused on childhood vaccination and maternal immunization. More recently introduced programs have expanded vaccination opportunities to other populations, including adolescents through human papillomavirus (HPV) vaccination and adults through COVID-19 vaccination. Within childhood immunization, the introduction of the second dose of measles-containing vaccine (MCV2) and the planned introduction of malaria vaccination at the time of this study presented additional implementation considerations.

Previous studies in Nigeria have generated valuable evidence on childhood immunization coverage, zero-dose and under-immunized children, service delivery challenges, and the introduction of new vaccines (Ahonkhai et al., 2022; Mahachi et al., 2022; McGavin et al., 2018; Wonodi et al., 2012). Research on COVID-19 vaccination has also contributed evidence on factors influencing vaccine acceptance and uptake, although comparatively limited qualitative evidence has examined program implementation (Ojumu et al., 2025). Less well understood is how factors influencing implementation and uptake interact within specific less-established childhood and adult vaccination programs. A better understanding of these factors could inform context-specific strategies for strengthening vaccination programs, improving equitable access and supporting vaccine delivery during future disease outbreaks.

Against this backdrop, in the parent study, we aimed to: (1) understand the factors influencing the implementation and uptake of less-established adult (COVID-19) and childhood (measles and malaria) vaccination programs in Nigeria; and (2) obtain stakeholder recommendations for optimizing these programs. This paper addresses the first objective, while findings related to the second objective have been published separately (Ojumu et al., 2026). The analyses are presented independently to provide focused consideration of the distinct yet complementary research objectives, drawing on evidence from multiple stakeholder groups and vaccination contexts.

## 2. Methods

### 2.1. Study design and setting

We conducted an exploratory qualitative study using focus group discussions (FGDs) and key informant interviews (KIIs) in Nigeria between October and November 2024.

We conducted an exploratory qualitative study using focus group discussions and key informant interviews (KIIs) in three states in Nigeria: Oyo and Nasarawa, representing low-to-medium vaccination coverage profiles (Table 1); and the Federal Capital Territory, Abuja (FCT). The FCT was not selected for its vaccination profile; rather, it was included in the study because the location had stakeholder groups of interest.

**Table 1:** Vaccination coverage in the study states at research design inception (2022)

| **Indicator** | **Nasarawa State** | **Oyo State** | **Data source** |
|---|---|---|---|
| DTP3 coverage (NDHS<sup>1</sup> 2019) | 60% | 44% | NDHS 2019 |
| Pentavalent vaccine (against diphtheria, tetanus, pertussis, hepatitis B, and haemophilus influenzae B (Hib) coverage (administrative, 2022) | ~100% | 64% | DHIS2<sup>2</sup> Nigeria 2022 |
| MCV1 (measles first dose, administrative, 2022) | 88% | 67% | DHIS2 Nigeria 2022 |
| MCV2 (measles second dose, administrative, 2022) | 37% | 36% | DHIS2 Nigeria 2022 |
| COVID-19 vaccination performance (2022) | Ranked top 5 states nationally | Considered medium performance | NPHCDA<sup>3</sup> 2022 |

<sup>1</sup> Nigeria Demographic and Health Survey
<sup>2</sup> District Health Information Software
*Note: NDHS survey-based estimates and DHIS2 administrative data differ owing to denominator and reporting methodology differences; both are presented here as complementary data sources.*
<sup>3</sup> National Primary Health Care Development Agency

In Oyo and Nasarawa, we purposively selected two local government areas (LGAs) /districts: one urban and one rural. Within each LGA, we selected two wards/sub-districts. In Nasarawa, the study was conducted in Lafia (urban) and Doma (rural) LGAs. The study sites in Lafia LGA were Chiroma and Gayam, whereas those in Doma were Madauchi and Sabon Gari. In Oyo, the study was conducted in Ibadan Northwest (urban) and Ibarapa East (rural) LGAs. The study sites in Ibadan Northwest LGA were Ward 4 (Ori-eru Area) and Ward 9 (Onireke Area). In Ibarapa East LGA, the study sites were Eruwa and Lanlate.

### 2.2. Recruitment

A maximum variation sampling approach was used, purposively selecting participants across eight groups: community members (parents/caregivers of children under five, and adults aged ≥18); community gatekeepers/leaders (CG); healthcare workers (HCW); program managers (PM); technical partners (TP); and policymakers. An in-country research partner team supported the data collection. Participants were contacted via telephone, email, or in person to obtain interest in participating. All participants were aged ≥18 (see Table 2 for demographic information). Program managers facilitated access to health facilities for HCW interviews; community gatekeepers assisted with FGD recruitment.

**Table 2:** Socio-demographic characteristics of study participants by study location.

| **Variables** | **Location** |  |  |
|  | **Nasarawa State (n=65)** | **Oyo state (n=60)** | **FCT (n=7)** |
|---|---|---|---|
| **Participant type** |  |  |  |
| Community member (CM) | 42 | 37 | - |
| Community gatekeeper/leader (CG) | 4 | 4 | - |
| Healthcare worker (HCW) | 7 | 12 | - |
| Program manager (PM) | 10 | 7 | - |
| Technical Partner (TP) | 2 | - | 1 |
| Policymaker (also had program management responsibilities) | - | - | 6 |
| **Sex** |  |  |  |
| Female | 25 | 48 | 3 |
| Male | 40 | 12 | 4 |
| **Educational level** |  |  |  |
| None | 10 | - | - |
| Primary | 15 | 1 | - |
| Secondary | 11 | 24 | - |
| Post secondary | 29 | 35 | 7 |
| **Type of residence** |  |  |  |
| Urban | 36 | 32 | 7 |
| Rural | 29 | 28 | - |

We conducted eight FGDs and 53 KIIs with 132 participants from October 21 to November 12, 2024. All participants provided written informed consent before enrolment in the study. Most people invited to participate agreed to participate in the study. A few participants were unable to take part due to competing priorities. The technical partner participant group in Oyo was unrepresented due to organizational approval constraints. This was considered during analysis.

### 2.3. Data collection

Eight FGDs (four per state; nine to eleven participants each; approximately 45 minutes) were conducted in local languages — Yoruba in Oyo and Hausa in Nasarawa. Fifty-three KIIs (52 in-person, one teleconference; 30–60 minutes each) were conducted in English, Yoruba, or Hausa according to participant preference. Data were collected by a team of eight trained in-country data collectors and the first author (then a doctoral candidate). FGDs and KIIs were conducted until data saturation was reached (Guest et al., 2006).

Research assistants received training in qualitative interviewing, reflexivity, and ethical conduct; debriefing sessions and transcript review were conducted throughout the study to ensure consistency.

The socio-ecological model (SEM) – Figure 1, which highlights multiple levels of influence on health behaviors and health outcomes within a complex ecological context (Kilanowski, 2017; Sallis & Owen, 2015) was the organizing framework for our study.

**Figure 1:**
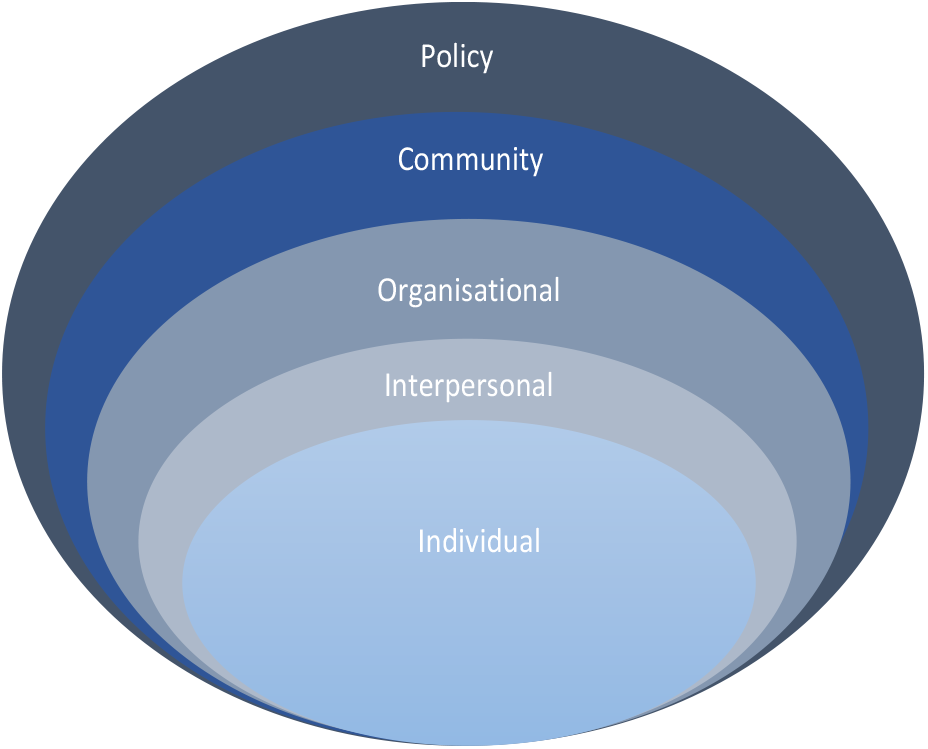
The socio-ecological model adapted from Sallis and Owen (2015)

### 2.4. Data analysis

Recordings were transcribed verbatim; local-language transcripts were first transcribed in the original language and then translated into English to preserve meaning. The first author reviewed all English transcripts and verified a random selection of transcripts against the original audio recordings. Data were anonymized and analyzed using NVivo 15.

Analysis proceeded in two phases. First, an inductive thematic analysis was conducted (Braun & Clarke, 2006, 2014) with the first author (AO) independently developing initial codes and themes, followed by iterative review (Williams & Moser, 2019) by the supervisory team (ACS, OF, and PG) until consensus was reached. SEM categories were not used to direct primary coding. Second, emergent themes were mapped to the SEM to organise findings by level of influence. The SEM thus served an organising function rather than an analytical one. This sequential approach — induction first, theoretical mapping second — was adopted to minimise the risk of forcing rich data into pre-specified categories. Themes were also examined for geographic patterns, cross-stakeholder variation, and convergence or divergence across adult and childhood vaccination contexts. Data analysis was iterative. Saturation was assessed iteratively during and after data collection by monitoring whether additional FGDs and interviews yielded new codes or themes relevant to the study objectives across participant groups, locations, or vaccine program contexts.

To mitigate potential interpretive bias from the first author’s prior professional experience in Nigerian immunization programs, reflexive memos were maintained throughout, and supervisory oversight provided an additional safeguard for rigor.

## 3. Results

### 3.1. Socio-demographic characteristics of study participants

A total of 132 participants were recruited: 79 in eight FGDs and 53 in KIIs. The majority were community members (59%) and female (58%), with a mean age of 39.5 ± 13.5 years (range 20–90). More than half of the participants were urban residents. (Table 2).

### 3.2. Factors influencing the implementation of adult COVID-19 vaccination

#### a) Health system readiness for vaccine delivery

HCWs, PMs, TPs, and policymakers across all sites described challenges with health system readiness that constrained the COVID-19 vaccination rollout. Vaccine supply inadequacy, the reduced shelf life of donated vaccines at the outset of the rollout, and complex cold chain requirements created access constraints.

Limitations in information management systems — including inadequate data management tools, sub-optimal data collection protocols, and data interoperability failures across locations — impacted participants’ ability to complete their vaccination series when away from their usual place of residence.

> *“I had another program that I was doing in Kano. And in Kano, when I told them I had taken the first dose, they said no… I was unable to complete my COVID-19 vaccination while in Kano. Kano could not allow me to receive the second vaccination because entering it in their data was an issue.”* (PM3, Nasarawa).

Data management bottlenecks also created HCW workload challenges, as new workflows required vaccinators to synchronize vaccination cards and registers simultaneously with administering vaccines.

Specific to Nasarawa, a PM highlighted that planning for COVID-19 vaccination using an underestimated denominator and historical population data, rather than Geographic Information Systems (GIS) data, led to an overestimation of vaccination coverage.

#### b) Required system adaptations for the non-traditional adult cohort

A TP described how program adaptations were necessary for the COVID-19 rollout, driven both by the non-traditional adult cohort and by the need to adapt preparatory activities such as training to pandemic conditions.

> *“… we tried to adapt best practices from our childhood vaccine program. However, with the COVID vaccine, it was a whole different ballgame. …the infection was not targeted at the existing child vaccination program, which has solid structures. …We had a different cohort… outside the primary vaccination cohort… we had to design strategies to suit that…Our trainings were different because of the restrictions….”* (TP, FCT).

Adaptations included recipient prioritization, with frontline HCWs vaccinated before the general population, and subsequent program deprioritization — distinguishing COVID-19 from routine childhood vaccines that remain immunization schedule components.

> *“COVID-19 has been deprioritized right now. There is not so much on COVID anymore.”* (Policymaker4, FCT)

#### c) Adaptive, community-responsive service delivery and its costs

Across all locations, diverse service delivery modalities — fixed-site, outreach, and campaign approaches — were described as enabling broader reach, alongside culturally sensitive strategies such as adapting the dressing of vaccinating teams to community norms in Nasarawa. However, these approaches created substantial HCW workload challenges and congestion at vaccination sites, which directly deterred uptake, particularly in urban Lafia.

> *“We vaccinated a lot of people … there was HCW fatigue. Imagine vaccinating in campaign mode. …there was a time when we reached over 100,000 vaccinations per day across the thirty-six states.”* (Policymaker6, FCT)
>
> *“What made me not be vaccinated is that the population was too much, I was at this hospital from morning to evening, and I was not vaccinated…”* (FGD-P8, Lafia).

#### d) Stakeholder coordination at unprecedented scale

Policymakers, PMs, and TPs in Nasarawa and the FCT described the COVID-19 rollout as requiring unprecedented stakeholder coordination, extending beyond the usual EPI cohort to the private sector, presidential task force, and cross-sectoral government engagement. High-level political ownership and government leadership were identified as key enablers of implementation.

> *“We had to coordinate with a wider stakeholder cohort… for childhood vaccines, we have our target cohort… with the COVID vaccine, … we had to expand that group…”* (TP, FCT).
>
> *“There was a strategy group at the federal ministry level … a strategy group at the NPHCDA level. Every state had its strategy group … it was properly coordinated from the statehouse. The presidential task force led all the initiatives … I do not think any vaccine has seen that kind of level of coordination.”* (Policymaker4, FCT)

### 3.3. Factors influencing the uptake of adult COVID-19 vaccination

#### a) Vaccination service accessibility

Access to vaccination services was a direct driver of uptake described by CMs, CGs, and PMs. While ease of access motivated uptake, difficulty accessing services, particularly for individuals who had relocated, was a significant barrier. The absence of guidance on completing a series in a new location, compounded by data interoperability failures, prevented motivated individuals from accessing required doses

> *“I got my first dose here. I was supposed to get the second dose, but I travelled to Nsukka. … In Nsukka, it was difficult to find a place to get vaccinated …in the general hospital. The problem was getting vaccinated… in that big hospital, it was a very big deal. I had to bribe my way in to get it.”* (Community-based HCW, Doma).

#### b) Self-preservation and the duty of care to family members

Self-preservation was a primary motivator for COVID-19 vaccination among CMs and HCWs, while safety concerns — including fears of adverse events witnessed or heard about from others — deterred uptake among others. Safety concerns were more frequently cited in Nasarawa than

Oyo, and more common among urban than rural Nasarawa participants, with no marked urban-rural difference observed in Oyo.

> *“I did not receive the COVID-19 vaccine because my husband received the vaccine and was seriously ill; that is why I refused to be vaccinated, and he also refused to allow me to be vaccinated.”* (FGD-P6, Lafia).

#### c) Opportunity cost of vaccination: competing livelihood demands

CMs across Nasarawa and Oyo described how occupation with work, farming, or education prevented vaccination. This pattern was reported in both urban and rural settings, although the nature of the competing activity differed: farming and crop protection in rural Nasarawa and trade in urban and rural Oyo.

> *“Why I did not receive the vaccine was that I was at the farm because people were grazing and stealing my crops, so I had to go back to the farm and stay there for some time.”* (FGD-P10, Gayam).

#### d) Knowledge, beliefs, and personal conviction about disease and vaccination

CMs, HCWs, and PMs demonstrated that knowledge and trust in COVID-19 as a real disease, information about COVID-19 and vaccines were the foundation for vaccination uptake decisions. Some HCWs who disbelieved in COVID-19’s existence declined vaccination; others cited prior positive vaccination experiences as grounds for confidence.

> *“I did not go for the vaccines, and I have no reasons. I just felt that there is no disease (COVID-19).”* (Facility-based HCW, Lafia).

A notable sub-theme, prominent among policymakers, was that educational attainment did not reliably predict COVID-19 vaccine acceptance. Personal conviction, shaped by social networks, trust, and lived experience, was identified as a more proximal determinant.

> *“I think from the experience from immunization programming, COVID, yes, was a totally different thing … we had a whole lot of elites, highly educated folks who still did not take the vaccine … totally illiterate people who could not read anything at all still took the vaccine. I think it was just based on personal conviction, most of it.”* (Policymaker4, FCT)

#### e) Vaccine dosing schedule preferences

A theme prominent among HCWs and PMs from urban areas of Nasarawa, but not raised in Oyo, was adult preferences for single-dose vaccine products. The multi-dose requirement imposed transport and scheduling burdens that deterred completion of the vaccination series, with the single-dose COVID-19 formulation described as markedly better accepted than multi-dose alternatives.

> *“I would have opted for one-dose vaccination if it were available, because the idea of coming back to receive 3 doses is quite discouraging… I was among those who advocated for a single-dose vaccine… a single dose of the COVID vaccine, most adults would prefer that.”* (PM3, Nasarawa).
>
> *“When the COVID-19 vaccine was introduced, there were Pfizer and JJ (Johnson and Johnson). So, most of the vaccines that have first and second doses, people did not respond to them like Johnson and Johnson, which only has one dose.”* (Facility-based HCW, Lafia).

#### f) Sociocultural factors: religious beliefs, ethnicity, gender norms

Religious beliefs, ethnicity, and gender norms shaped COVID-19 uptake across all sites and participant groups. Views on religion diverged: some participants described religious authority as overriding scientific reasoning and increasing hesitancy, while others attributed religious resistance to misinformation rather than doctrine, noting that some members of religious communities accepted vaccination when mandated for travel.

> *“Some people’s religion is against taking injections, especially the Osun people. When they are sick, they believe getting water from Osun will heal them. …some ethnic groups are against taking injections; some people from Cotonou do not take injections.”* (PM7, Oyo)
>
> *“I think it was more around a personal view…eventually, Christians who needed to travel came for the vaccine. Muslims who needed to travel came for the vaccines because, at some point, it was just compulsory to get the vaccines to enter a couple of countries… It was a general refusal based on misinformation rather than difficulty with any of the groups.”* (PM4, FCT)

Language and ethnic barriers were raised specifically in Oyo, where communication gaps challenged vaccination of Hausa-speaking migrant communities. Male household heads restricting vaccination decisions was documented in both states.

#### g) Peer and non-peer vaccination narratives and endorsements

Positive narratives and endorsements from peers and non-peer sources, including HCWs, government officials, and religious leaders, influenced uptake across all sites. The President’s public receipt of the vaccine was cited in Nasarawa as a powerful motivator, with HCW self-vaccination serving a similar function.

> *“I said I must receive the vaccine because the President had received the* [COVID-19] *vaccine, and nothing had happened to him…”* (FGD-P3, Lafia).

#### h) Vaccine misinformation: unprecedented complexity and digital amplification

COVID-19 misinformation was consistently described as qualitatively different from misinformation around routine childhood vaccines: more deeply entrenched, globally amplified via social media, and far harder to manage. Policymakers drew a clear contrast between established community trust in EPI vaccines and the hostile information environment surrounding COVID-19.

> “*Rumours were too much that if they give you the injection, you would be sick, and I do not want to involve myself with the sickness.”* (FGD-P2, Chiroma).

#### i) Vaccine-specific hesitancy in persons who previously embraced vaccination

A striking finding with implications for adult vaccination program design was the emergence of vaccine-specific hesitancy among individuals who had readily accepted routine childhood vaccines. In one FGD in Nasarawa, all 11 parents/caregivers had vaccinated their children against measles and expressed willingness to vaccinate for malaria — yet none had received the COVID-19 vaccine. Their reasons centred on safety fears, rumours of adverse events, and COVID-specific distrust, rather than generalised vaccine hesitancy.

> *“We don’t believe in that vaccine because most people were sick after receiving the vaccine; that is why we all got scared, that is why we refused to receive the vaccine.”* (FGD-P4, Chiroma)

#### j) Policy-level factors: mandates, schedule changes, and incentives

##### Mandatory vaccinations

Mandatory vaccination requirements, including travel and civil service mandates, prompted uptake among some participants. This effect was reported across both urban and rural Nasarawa, but only among rural residents in Oyo.

> *“All healthcare workers were forced to be vaccinated. And, for civil servants, it was mandatory for all of us. It was a government policy, so we needed to comply.”* (PM3, Nasarawa)

##### Changes to vaccine dosing schedule policies

Mid-rollout policy changes permitting series completion with a different vaccine product created confusion and deterred completion among some adults. As one Nasarawa PM noted, unlike a child who can be given a substitute dose without discussion, an adult will reason and may decline.

> *“You know, for us, if you take Moderna, the second dose will be Moderna. When you take Pfizer, the second dose will be Pfizer. But later they changed it…. They changed it because when there were no Moderna or Pfizer, they said that even if you take the first dose of Pfizer and the second dose of AstraZeneca, you can still take AstraZeneca. … So, for me, I knew of somebody who refused it. They said… Why are they changing now? And you know, for a child, you can give. For an adult, he will reason (sic).”* (PM4, Nasarawa).

##### Incentives

Community members linked their willingness to engage with vaccination services to broader perceptions of governmental care and reciprocity. For several participants, the co-delivery of food or material support alongside vaccines was framed as a signal that the government was invested in their overall well-being rather than narrowly concerned with disease prevention.

> *“Once they bring out food, we will surely go for vaccines.”* (FGD participant P4 & P8 Ward 9, Ibadan northwest).

### 3.4. Factors influencing the implementation of childhood measles second-dose vaccination

#### a) Health system readiness: supply, data, and perceived ease of introduction

PMs and TPs in Nasarawa and the FCT characterised MCV2 introduction as substantially easier than the COVID-19 rollout, citing existing EPI infrastructure, familiar workflows, established community trust, and prior client confidence in measles as a known antigen.

> *“It was easier because the measles vaccine is not entirely a new vaccine, so the clients had confidence in the vaccine. … What we just needed to make them understand was this is a booster… to augment the action of that other vaccine. It was a lot easier, honestly.”* (TP, Nasarawa)

This operational ease was in tension with persistently low MCV2 coverage: 37% in Nasarawa and 36% in Oyo at the time of research inception (Table 2). A Nasarawa PM noted that low coverage, which had prompted a catch-up campaign at the time of study, indicated the introduction had not succeeded as well as expected.

> *“Seriously, it has not been easy because, as of now, that is the problem we are facing, measles 2 coverage is still very, very low; that is what prompted this measles vaccine campaign we are doing now.”* (PM6, Nasarawa)

Specific to Nasarawa, a PM identified a structural supply-demand mismatch arising from the use of outdated 2006 population projections to derive vaccine targets.

#### b) Sub-optimal reminder and tracking systems at new vaccination touchpoints

Across participant groups, existing MCV2 reminder and tracking systems were considered insufficient to reliably identify and re-engage children who missed the second dose at 15 months. HCW workload was cited as a direct constraint on follow-up capacity.

> *“You see, some of the challenges seen during our last EPI review meetings with our health workers is that there is a poor tracking system.”* (PM6, Nasarawa)

#### c) Policy operationalisation: Multi-dose vial policy (MDVP) non-utilisation and daily vaccination scheduling

Policymakers and HCWs described two policy-implementation gaps affecting MCV2. First, wastage concerns led to MDVP non-utilisation at the point of service, despite guidance requiring that vials be opened for a single child.

> *“A vial of the vaccine, when you dilute it, is for 10 people, so you know we are doing immunization daily in Lafia here. Sometimes, when they come from Monday to Friday, it will be only a child, and when we dilute a vial, it will be wasted. There are complaints that the wastage rate is too high. So, when you ask them to come back, they will find it difficult to come back.”* (Facility-based HCW, Lafia)

Second, the daily vaccination policy was not consistently implemented. Services were offered only on certain days of the week in some facilities, which conflicted with caregivers’ schedules and was cited as a direct driver of missed second doses.

> *“…Some days may not be convenient for the caregivers. That is why we encourage daily vaccinations. If somebody comes, give. Do not specify Wednesday, or once every two weeks, or once a week. It does not favour everybody. So, these are all the reasons why a second dose is a problem.”* (Policymaker5, FCT)

### 3.5. Factors influencing the uptake of childhood measles second dose vaccination

#### a) Duty of care and AEFI concerns: the role of male household authority

Parental and caregiver decisions on MCV2 were shaped by duty of care perceptions, AEFI concerns, and uncertainty about multiple doses. Male household authority figures, including fathers and grandfathers, notably discouraged vaccination when they perceived AEFIs or considered the child already sufficiently vaccinated, pointing to a household governance dimension of childhood vaccination that extends beyond the mother.

> *“Whenever he (child) receives the vaccine, he will cry and develop a fever, which is why the grandfather is refusing for us to take the immunization.”* (FGD-P8, Lafia).
>
> *“There is something I don’t understand about the vaccines. Yesterday, my wife said some people came to the church and gave our children the vaccines. … How many times are they going to give children the vaccines? I was planning to tell my wife not to allow them to give our children any measles vaccine again. I think if there is any development, they should let us know. I see no reason why a child will be receiving more than 5 doses.”* (Facility-based HCW, Lafia)

The second quote is particularly instructive: the speaker is himself an HCW yet expresses the same reservations as a lay caregiver when the beneficiary is his own child, demonstrating that professional knowledge of vaccination does not automatically translate to household acceptance.

#### a) Opportunity cost of vaccination: livelihood demands and financial barriers

Livelihood demands, particularly farming during the rainy season, deterred return for the MCV2 dose across both states. In rural Nasarawa, geographic distance compounded this with transport costs, creating a dual burden many households could not easily absorb.

> *“Also, some of them have travelled far. Like my community here, during the rainy season, they will be in the farm, which is very far from the health facility. Some of them are not traceable because there is no service in their area. And some of them travel out to go and search for their daily food. That is one of the reasons they do not come for the second dose of measles. Another major problem is transportation fares to health facilities…”* (PM8, Nasarawa).

#### b) Parental/caregiver knowledge, schedule recall, and prioritisation of vaccination

Poor parental understanding of MCV2’s purpose and schedule was a key uptake determinant across both states, with no marked urban-rural difference. Common patterns included believing child was ‘already strong’ after the first dose, the first dose was sufficient, forgetting the appointment, and not understanding the second dose as distinct from the first.

> *“After the first dose, they believe the vaccine is enough after 1 year.”* (Facility-based HCW, Ibadan Northwest)
>
> *“We know some parents or caregivers are not coming because they forget.”* (PM1, Nasarawa)

A subset of participants, including HCWs, attributed missed second doses to parental negligence.

#### c) Sociocultural factors: religion, gender norms, and ethnicity

Religious and traditional beliefs, gender norms, and language barriers shaped MCV2 uptake in both states. Male household decision-making authority, including that of non-parental figures such as grandfathers, was documented across both states. Language barriers affecting Hausa-speaking migrant groups were raised only in Oyo, reflecting a context-specific challenge in southwestern Nigeria

> *“…the language barrier, if the Hausa person came to the clinic now, he may not know what they wrote on the card, maybe she should come back for the second dose, or when is the next appointment.”* (PM1, Oyo)
>
> *“…somebody paid their transport to come … you say I’m not giving you [vaccines]… I won’t be able to come back… Do I have enough information to explain when I go home? Because we keep forgetting if you get home and tell your husband that this thing did not work* [vaccines not offered]*, and you get up and want to go next time. You are not going to go anywhere!”* (TP, Abuja)

#### d) Peer and non-peer vaccination narratives

Positive vaccination narratives from other mothers, shared within communities and at facilities, influenced MCV2 uptake in both states, with caregiver testimonies prompting some parents to return for the second dose.

> *“A caregiver will now stand up and give a testimony on what prompted her and what she has seen in her baby’s body … so from there it can prompt others to come for the measles second dose.”* (Facility-based HCW, Lafia).

#### d) Population movement and absence of cross-location program guidance

As with COVID-19, population mobility affected MCV2 series completion in both states, compounded by the absence of guidance on continuing vaccination in a new location.

> *“It is not as if they are not taking it. … some of them are mobile, and they migrate from one place to another because of business or other issues.”* (CG, Ibadan Northwest)

#### e) Incentives

CMs and HCWs described how material incentives encouraged parents/caregivers to turn out for vaccination.

> *“Like this RI…, we saw the support of some centre, they will teach the nursing mothers how to cook, and after cooking this food, the mothers will eat it, the centre, which is doing this, always has a large number of mothers coming to the facility.”* (FGD-P2, Eruwa).

### 3.6. Factors anticipated to influence the implementation of childhood malaria vaccination

Although preparation for the malaria vaccination rollout was underway, vaccination with the malaria vaccine had not specifically commenced in Oyo and Nasarawa states at the time of data collection (October–November 2024). Participants’ accounts in this section, therefore, reflect anticipated factors.

#### a) Service design considerations for malaria vaccination given new vaccination touchpoints

PMs and TPs expressed concern that the malaria vaccine’s five, six, and seven-month schedule introduces touchpoints with no existing EPI caregiver contact in Nigeria. Unlike the measles second dose, which has an established 15-month contact, the malaria vaccine requires attendance at entirely new points in the immunization calendar, described by PMs as a ‘herculean task’.

> *“Having looked at the targeted cohort, you know that we have a very big task ahead of us because there is no cohort that is being captured in all of our antigens like this.”* (PM5, Nasarawa)

HCWs in Oyo were less concerned about rollout difficulties, provided the schedule change was clearly communicated to caregivers to avoid the new five-month contact being missed or confused with existing visits.

> *“…there would be awareness, so after taking the vaccine at 14 weeks, before they come back to receive vitamin A, we will tell them to come back at five months for the vaccine.”* (Facility-based HCW, Ibarapa East)

This divergence mirrors a pattern seen with measles: frontline HCWs tended to underestimate structural implementation challenges compared with program managers with system-level oversight responsibilities.

#### b) Cold chain and supply chain readiness

A TP highlighted that malaria vaccine introduction would add further demands to an already-stretched cold chain and supply chain, echoing challenges documented for both COVID-19 and measles.

> *“…Bringing in an additional vaccine, what does it require? How does it affect the existing processes we have in place? You know now that you are adding so many vaccines to the schedule. How does it affect the distribution?”* (TP, FCT)

#### c) Expanded stakeholder coordination requirements

A TP noted that introducing the malaria vaccine would require coordination with a substantially broader set of stakeholders than a standard EPI vaccine introduction, noting specifically that the national malaria control program would need to be integrated into the vaccine rollout planning.

> *“Malaria affects people across all ages…Now that we are bringing a vaccine for childhood malaria, how are we coordinating with the national malaria control program? In designing our strategies, how are we considering what they have done — are there opportunities to leverage or integrate?”* (TP, FCT)

### 3.7. Factors anticipated to influence the uptake of malaria vaccines

#### a) Parental keenness driven by knowledge and lived experience of malaria burden

Across all participant groups and locations, malaria was widely known, and its burden deeply felt, with a vaccine anticipated to be welcomed by communities. Unlike COVID-19, whose existence was contested by some, malaria is part of everyday lived experience. This familiarity was a positive motivational driver for anticipated uptake, with no marked urban-rural difference.

> *“We will receive the vaccine and even call others to get it.”* (FGD-P8, Ibadan Northwest)

This cross-program, cross-location enthusiasm distinguishes the malaria vaccine’s demand-side prospects markedly from the contentious uptake environment that surrounded COVID-19.

#### b) Concerns about multiple injections and AEFI

Despite broad community enthusiasm, a TP and policymaker anticipated that caregiver concerns about the already injection-dense infant schedule could dampen uptake of an additional vaccine series. This concern was raised by program-level participants rather than community members.

> *“It would require a lot of work because parents are already complaining of the multiple vaccines given to their children and their implications. At a particular visit, 6, 10, and 14 months always get like four or five vaccine doses, up to three or four injectables. This is already a lot … there is also an increased AEFI risk with more vaccines.”* (TP, FCT)

#### c) Anticipated access barriers at new vaccination touchpoints

PMs, policymakers, and TPs anticipated that three new malaria vaccination touchpoints would impose significant access burdens on caregivers, particularly in rural and lower-income households. The challenge was framed not as unwillingness to vaccinate but as a structural constraint: time, transport costs, and competing livelihood demands could make repeated facility visits at five, six, and seven months logistically and financially difficult.

> *“…a lot of visits to the facility will be a big access issue… access in terms of time required to do that, access in terms of the financial resources for transport to come all the way when the five or six visits are already challenging, and now, you are increasing it. So, these are the things that anybody bringing malaria vaccine should really, really consider.”* (TP, FCT)

This differs from the opportunity cost themes documented for COVID-19 and measles, where caregivers missed known doses due to competing demands. For the malaria vaccine, the concern is that new touchpoints at ages with no existing EPI routine create a structural gap between the program schedule and caregivers’ health-seeking routines.

#### d) Out-of-pocket cost of antimalarials as a motivator for a free malaria vaccine

Across both states and urban and rural settings, the financial burden of out-of-pocket antimalarial treatment was anticipated to motivate uptake of a free malaria vaccine, offering caregivers a concrete economic rationale distinct from disease-prevention messaging.

> *“…so if they now want to give you a vaccine for free, and you will not rush it. Don’t you know how much Coartem costs? So, for this malaria vaccine, people will really take it ‘o’* [emphasis], *in my own opinion.”* (CG, Ibarapa East)

### 3.8. Conceptual framework for understanding factors influencing the implementation and uptake of less-established adult and childhood vaccination programs

After the findings were mapped to the SEM’s levels of influence, they aligned with the SEM’s individual, community and interpersonal, organizational, and policy levels. Implementation factors operated primarily at the health system and policy levels. Uptake factors spanned individual motivations, community and interpersonal drivers, health system factors, and policy levels. A summary of implementation and uptake themes by program, SEM grouping, geographic pattern, participant groupings, and theme breadth reflecting the spread of the evidence in this study is provided in Supplementary Material 1.

As the SEM, in its original form, could not adequately represent the cross-programmatic comparison among three vaccination program studies simultaneously, a conceptual framework building on the SEM domains was developed (Figure 2).

**Figure 2:**
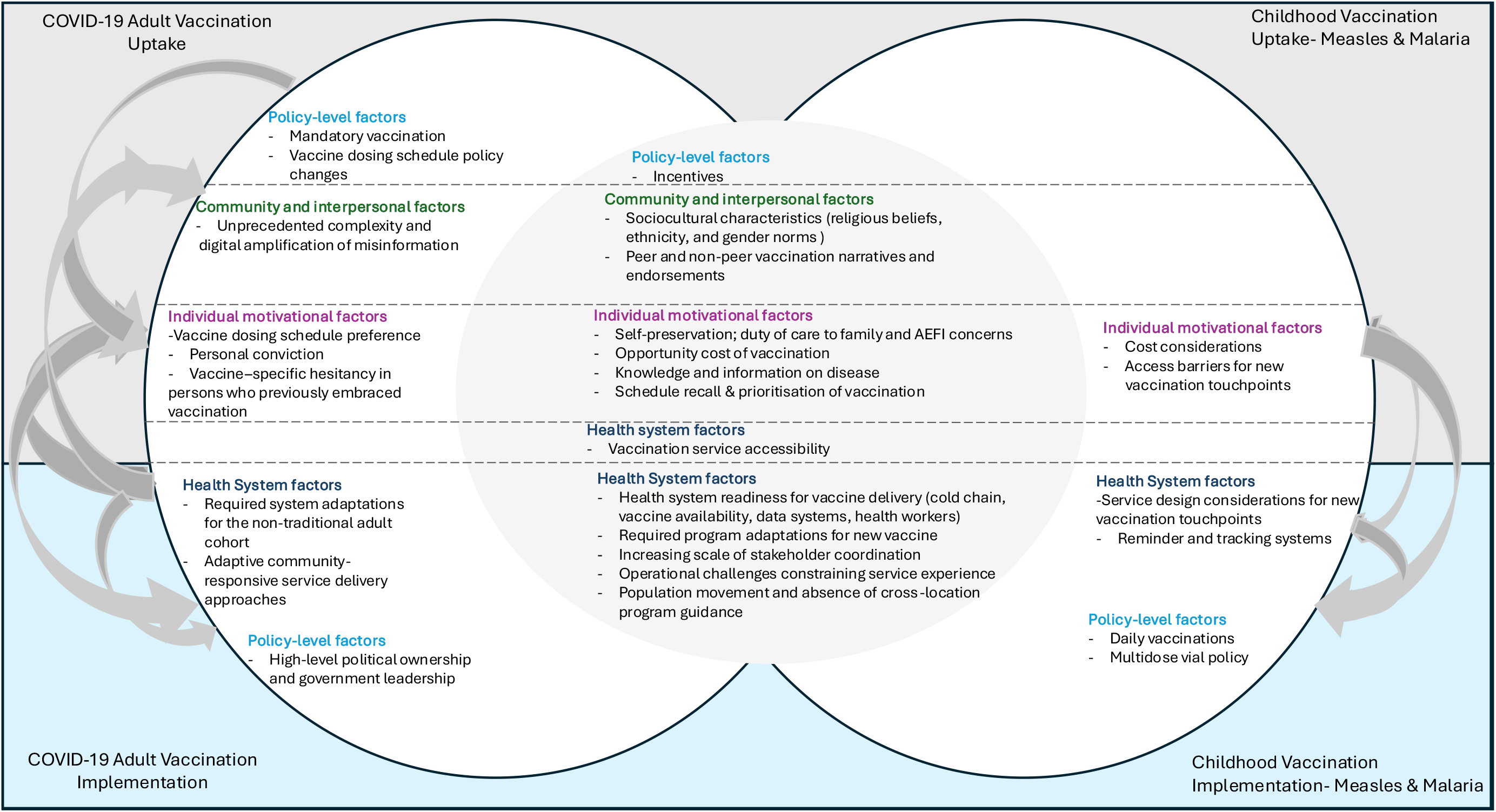
Conceptual framework showing interrelated factors influencing the implementation and uptake of less-established adult (COVID-19), childhood (measles and malaria), and vaccinations in Nigeria.

Shared factors across adult and childhood contexts appear at the intersection of the Venn diagram, including self-preservation and duty of care, knowledge of disease, peer and non-peer narratives, sociocultural norms, health system readiness, adaptive service delivery, and stakeholder coordination. Childhood-specific factors, including caregiver cost-benefit assessments, new vaccination touchpoint accessibility, and MDVP non-utilization, appear in the right circle. Adult COVID-19-specific factors, including complex misinformation, vaccine-specific hesitancy among previously adherent individuals, and dosing schedule preferences, appear on the left. Bidirectional arrows represent the dynamic feedback between implementation and uptake.

Categorization of factors within SEM domains is inherently interpretive; many operate across multiple levels. For example, mandatory vaccination requirements were classified as policy-level because participants described them primarily as institutional mandates, yet they also shaped individual decisions. High-level political ownership operates primarily at the policy level, with secondary effects on the health system as political leaders mobilized coordination infrastructure. Domain boundaries, therefore, are analytical simplifications rather than definitive statements of exclusivity.

This framework represents the researchers’ interpretation of findings and has not been discussed with participants.

## 4. Discussion

By examining three vaccination programs within a single comparative qualitative study design, this study enabled a systematic comparison of the drivers of adult and childhood vaccination implementation and uptake. To our knowledge, this is the first paper to do so.

The study findings reveal both a shared foundation and distinctions with implications for vaccination program planning. At the last mile, adult and childhood vaccinations shared foundations. All three programs depended on the same cold chain, workforce, and logistics systems. Weaknesses in this shared infrastructure surfaced the same problems at different times; data interoperability failures that prevented COVID-19 series completion after relocation were similar to the mobility-related gaps highlighted in MCV2 completion. Prior evidence documents some of these challenges for individual programs (Emeka et al., 2022; Kanma-Okafor et al., 2022; Olaniyan et al., 2022); this study demonstrates they are cross-programmatic and systemic.

Sociocultural factors were shared determinants across programs. Religious beliefs, paternal household authority, ethnic and language barriers, and opportunity costs shaped uptake for both COVID-19 and measles and were anticipated to do so for malaria. Vaccination decisions are frequently mediated through male household authority structures, a program-agnostic pathway that could suppress coverage for any vaccine whose communication strategy does not treat male household heads as part of the primary audience.

Despite shared foundations, key distinctions emerged. Requirements for system adaptation varied. COVID-19 required extensive modifications for a non-traditional adult cohort. Measles could leverage existing EPI infrastructure but lacked systems for high coverage at the 15-month touchpoint. The malaria vaccine must create entirely new touchpoints at five, six, and seven months. Each vaccination program requires a different strategy.

The primary drivers of uptake also differed. For COVID-19, uptake was framed in terms of personal agency and self-preservation, with adults actively seeking scheduling convenience, as reflected in the preference for single-dose formulations in urban Nasarawa. For childhood measles, uptake was framed as parental duty of care, with non-vaccination sometimes attributed to negligence rather than structural barriers. Adult programs framing vaccination as civic duty are likely to be less effective than those emphasizing individual benefit.

Hesitancy differed in character across programs. For measles, concerns were practical: AEFI fears, injection fatigue, and uncertainty about a second dose. For COVID-19, hesitancy was structurally different: the disease’s novelty and globally amplified conspiracy narratives had positioned the vaccine as suspect before it reached the communities. That individuals who readily vaccinated their children against measles declined COVID-19 vaccination in this study suggests that these hesitancy types are qualitatively distinct.

Trust pathways converged and diverged. Across both programs, traditional and religious leaders carried trust capital that health officials could not easily replicate. Program-specific differences related to which level of the trust hierarchy mattered most: national-level endorsement was essential for COVID-19 uptake, whereas community- and facility-level mechanisms, including HCWs, mother peer networks, and religious leaders, were more relevant for MCV2.

Our findings corroborate prior evidence on data management challenges, operational barriers, including staffing and overcrowding (Fatiregun et al., 2021; Olaniyan et al., 2022), the enabling role of community influencers (Emmanuel et al., 2024), sociocultural influences including religion and gender, and vaccine safety concerns and conspiracy theories as barriers (Babatope et al., 2023; Ebimgbo et al., 2024). Our finding of MDVP non-utilization also supports prior Nigerian evidence of missed vaccination opportunities due to guideline-practice contradictions (Wallace et al., 2017).

Contrary to existing literature associating low childhood vaccination uptake with low maternal education (Balogun et al., 2017; Burroway & Hargrove, 2018; NDHS, 2019), this study provided examples that without personal conviction, educational attainment does not always increase vaccine uptake among adults, supporting cross-country evidence (Trepanowski & Drążkowski, 2024).

Parental keenness to vaccinate against malaria corroborates recent Nigerian cross-sectional surveys. (Ajayi & Emeto, 2023; Emmanuel et al., 2024; Olumide et al., 2025). The gaps we identified in parental prioritization of MCV2 vaccination have implications for malaria vaccination in Nigeria. Competing priorities that deterred measles series completion may be partially offset for the malaria vaccine by greater familiarity with the disease and the treatment cost burden as motivators. Nonetheless, parental enthusiasm must be matched by program efforts to ensure recall of the schedule across the three new malaria vaccination touchpoints.

A striking asymmetry in the data concerns political leadership. For COVID-19, high-level political ownership, through presidential task force coordination, public endorsement by officials, and civil service mandates, was a significant enabler of implementation and shaped uptake through social proof. No comparable political signal was documented for either childhood program. The scale of coordination mobilized for COVID-19 was highlighted as unprecedented; that such capacity exists within Nigeria’s system points to the potential of directing similar energy toward routine childhood vaccination.

At the individual level, all eleven caregivers in one Nasarawa focus group had vaccinated their children against measles yet refused the COVID-19 vaccine, demonstrating program-specific rather than generalized hesitancy. This mirrors a broader pattern: just as political energy concentrated around outbreak responses, individual trust consolidated around familiar vaccines. Nigeria has experienced recurring outbreaks of vaccine-preventable childhood diseases during the same period that COVID-19 received unprecedented political mobilization. The data raise a question this study cannot answer definitively but cannot avoid: whether equivalent political ownership directed toward childhood vaccination could produce comparable gains.

The convergence of findings across outbreak and routine contexts in this study suggests that underlying health system challenges influence both contexts and that routine and outbreak vaccination leverage the same infrastructure. We propose that routine and outbreak vaccination programs are better understood as interdependent components of an immunization delivery continuum, consistent with the Immunization Agenda 2030’s framing of routine and mass vaccination as complementary activities. (WHO, 2020). The framework from this study can inform understanding of factors in both contexts, though its applicability across different settings remains to be tested.

The identification of similar implementation challenges across routine and outbreak-response vaccination programs suggests that some underlying health system constraints may be relevant to both contexts. This highlights opportunities to strengthen vaccination delivery capabilities to support routine services, new vaccine introductions, and future outbreak responses. Such an approach is consistent with the Immunization Agenda 2030’s emphasis on strengthening health systems and coordinating routine vaccination with outbreak preparedness and response (WHO, 2020). However, differences in program requirements, target populations and delivery contexts underscore the need to adapt these capabilities rather than assume that the same approaches will be effective across programs. The conceptual framework developed from this study may inform understanding of implementation and uptake factors across vaccination contexts, although its applicability beyond the programs and settings examined requires further investigation.

Two findings warrant particular attention for future vaccination program design. First, vaccine-specific hesitancy highlights the importance of assessing vaccine perceptions during new program introductions, rather than assuming that acceptance of established vaccines will extend to newly introduced vaccines. Second, implementation challenges identified across routine and outbreak-response vaccination programs suggest opportunities to strengthen delivery capabilities relevant to both contexts. However, these capabilities may require adaptation to the needs of specific vaccines, populations and program settings.

## Strengths and limitations

This paper has several strengths but also some limitations. Strengths include participant diversity spanning the full implementation chain, a purposive contrast between two states with different coverage profiles and sociocultural contexts, and simultaneous examination of three programs across two vaccination cohorts. The first author’s prior experience in immunization programming provided contextual depth; reflexive notes and team review mitigated interpretive bias throughout.

Limitations include a restriction to two states and the FCT, which limits generalisability across all 36 Nigerian states, and limited technical partner representation in Oyo. Malaria findings reflect anticipated rather than experienced factors drawn predominantly from program-level stakeholders; post-introduction research will be needed. Some themes, including the influence of educational status on uptake, may warrant mixed-methods exploration. Convergence across two structurally distinct states suggests broader applicability to similar settings in Nigeria and other LMICs, though local adaptation will be required.

### Practice, policy, and future research implications

Our findings highlight the importance of adapting vaccination strategies to the specific characteristics of vaccines, target populations, and delivery contexts, while addressing health system constraints that may affect multiple programs. For adult vaccination, lessons from Nigeria’s COVID-19 response could inform the development of sustainable delivery arrangements beyond pandemic conditions. However, the findings suggest that existing acceptance of routine vaccination cannot be assumed to extend to newly introduced vaccines. Policymakers and program managers should therefore consider vaccine-specific perceptions, trust, perceived disease risk, and sociocultural influences when developing communication and community engagement strategies. These efforts should be accompanied by service delivery approaches that address practical barriers, including opportunity costs and accessibility, particularly for populations whose circumstances make conventional facility-based vaccination difficult.

For childhood vaccinations, our findings underscore the importance of addressing implementation requirements for new vaccines and additional touchpoints. In the case of MCV2, program planning should consider the challenges of maintaining vaccination contacts beyond early childhood schedules, as well as service availability and delivery arrangements. For malaria vaccination, anticipated caregiver enthusiasm, influenced in part by experiences with malaria and its treatment costs, may provide opportunities to encourage uptake. However, concerns about multiple injections, access to additional vaccination contacts and the demands of a multidose schedule warrant attention. Strategies to support caregiver understanding of the schedule, timely return for subsequent doses and completion of the vaccination series should therefore be considered.

Across programs, the findings reinforce the importance of addressing implementation and uptake as related dimensions of vaccination program performance. Strengthening vaccine supply, cold-chain capacity, data management and program coordination may help address delivery constraints, while locally adapted communication and community engagement approaches may respond to differences in vaccine perceptions and decision-making. Policymakers should also consider how vaccination policies, including scheduling requirements and changes to program guidance, are communicated and operationalized to minimize confusion among recipients and service providers.

### Implications for future research

The conceptual model developed in this study represents interpretations of the factors influencing vaccination implementation and uptake within the programs and contexts examined. As stakeholder appraisal of these models was beyond the scope of the study, future research could explore their relevance and applicability by engaging with vaccination recipients, healthcare workers, program managers, and policymakers. Further research could also examine the model’s applicability across other vaccination programs, populations and settings.

The findings also highlight opportunities for program-specific research. Studies examining adult vaccination outside pandemic conditions could investigate the relevance of vaccine-specific perceptions, trust, access barriers and program delivery arrangements identified in the COVID-19 vaccination context. For malaria vaccination, prospective research following program introduction could examine whether the anticipated implementation and uptake challenges identified in this study materialize, particularly those concerning additional vaccination touchpoints, multiple injections and completion of the recommended dosing schedule. Implementation research evaluating strategies to address these challenges could provide further evidence to inform program design and delivery.

## 5. Conclusion

This study identified individual, interpersonal, community, health system and policy factors influencing the implementation and uptake of less-established adult and childhood vaccination programs in Nigeria. The findings highlight the need to tailor vaccination communication, community engagement and service delivery strategies to specific vaccines, target populations and program contexts. Acceptance of established vaccines should not be assumed to extend to newly introduced vaccines or those deployed during outbreaks.

Implementation challenges identified across routine and outbreak-response vaccination programs also point to opportunities to strengthen delivery capabilities relevant to both contexts. Policymakers and program managers should therefore address program-specific influences on vaccination decisions alongside broader health system constraints. They should also consider how existing delivery capabilities can be adapted to support future vaccine introductions and outbreak responses.

## Data Availability

All data produced in the present study are available upon reasonable request to the authors

https://doi.org/10.17632/yvs5mtgj5y.1

## Ethical statement

All procedures complied with relevant laws and institutional guidelines. We obtained ethics approval from the University of Warwick Biomedical & Scientific Research Ethics Committee (BSREC 70/22-23) and the National Health Research Ethics Committee in Nigeria (NHREC Approval Number NHREC/01/01/2007-12/12/2023). Institutional approvals were obtained from each study location. All participants provided signed informed consent before enrolment in the study.

## Author contributions

AO conceptualized and designed the study with guidance from the ACS, OF, and PG. AO conducted the data collection with support from an in-country research partner. AO analyzed the data and developed the study report with guidance and input from the ACS, OF, and PG.

ACS, OF, and PG provided intellectual input and guidance throughout the manuscript development. Final approval was obtained from all the authors before submission.

## Funding

This study was funded at the Institute for Global Pandemic Planning at the University of Warwick, UK, as part of a doctoral program. The funders were not involved in the study design, data collection, analysis, or interpretation; the writing of the report; or the decision to submit for publication.

## Declaration of competing interests

The authors declare no known competing financial interests or personal relationships that could have influenced the work reported in this paper.

## Data statement

Non-confidential research data are available at doi: 10.17632/yvs5mtgj5y.1.

## Acknowledgements

We gratefully acknowledge all study participants. The support of Preston Associates International Development Ltd. for the study data collection is appreciated and acknowledged. We acknowledge the Institute for Global Pandemic Planning at the University of Warwick, UK, for funding this research. The feedback from peer reviewers is also gratefully acknowledged.

## Notes

### Competing Interest Statement

The authors have declared no competing interest.

