## Supplementary material 1 for "Factors influencing outbreak and routine vaccination in Nigeria: a qualitative comparative study of adult COVID-19 and childhood measles and malaria programs"

### Supplementary material 1: Summary of implementation and uptake themes by program, Socio-ecological model grouping, geographic pattern, participant groupings, and theme breadth

Table 1: Table 1: Summary of implementation and uptake themes by program, SEM level, geographic pattern, participant groupings, and theme breadth

| **Theme** | **Program(s)** | **SEM level** | **Nasarawa** | **Oyo** | **FCT** | **Participant groups reporting theme** | **Breadth*** |
| --- | --- | --- | --- | --- | --- | --- | --- |
| **IMPLEMENTATION FACTORS** | | | | | | | |
| Supply, cold chain & data management challenges | COVID-19; Measles; Malaria (anticipated) | Health system | Yes (+ denominator issue) | Yes | Yes | HCW, PM, TP, Policymaker | ●●● |
| Adaptive community-responsive service delivery | COVID-19 | Health system | Yes | Yes | Yes | PM, HCW, TP, CM, CG | ●●● |
| New vaccination touchpoints as implementation challenge | Measles; Malaria (anticipated) | Health system | Yes | Yes | Yes | PM, TP, Policymaker, HCW | ●●● |
| Required system adaptations (non-traditional cohort) | COVID-19 | Health system / Policy | Yes | Yes | Yes | TP, PM, Policymaker | ●● |
| Unprecedented stakeholder coordination | COVID-19; Malaria (anticipated) | Policy / Health system | Yes | No | Yes | Policymaker, PM, TP | ●● |
| MDVP non-utilisation; daily vaccination policy gap | Measles | Policy | Yes (Lafia urban) | No | Yes | Policymaker, HCW | ● |
| **UPTAKE FACTORS** | | | | | | | |
| Sociocultural factors: religion, ethnicity, gender norms | COVID-19; Measles | Community / Interpersonal | Yes | Yes (+ language barriers) | Yes | CM, CG, HCW, PM, Policymaker | ●●● |
| Opportunity cost (work, farming, transport) | COVID-19; Measles | Individual | Yes (farming primary) | Yes(farming/trade) | No | CM, HCW, PM | ●●● |
| Knowledge of disease and trust in vaccines | COVID-19; Measles | Individual | Yes | Yes | Yes | CM, HCW, PM, Policymaker | ●●● |
| Self-preservation / duty of care | COVID-19; Measles | Individual | yes (more safety concerns) | Yes | No | CM, HCW, PM | ●●● |
| Peer and non-peer endorsements | COVID-19; Measles | Community / Interpersonal | Yes | Yes | No | CM, CG, HCW, PM | ●●● |
| Population movement without cross-location programme guidance | COVID-19; Measles | Health system | Yes | Yes | Yes | CM, CG, HCW, PM, TP | ●●● |
| Complex misinformation / digital amplification | COVID-19 | Community / Interpersonal | Yes | Yes | Yes | CM, CG, HCW, PM, Policymaker | ●●● |
| Parental keenness from lived experience of malaria burden | Malaria (anticipated) | Individual | Yes | Yes | No | CM, HCW, PM, TP | ●●● |
| Mandatory vaccination policies | COVID-19 | Policy | Yes (urban + rural) | Yes (rural only) | No | CM, PM, Policymaker | ●● |
| Out-of-pocket antimalarial cost as uptake motivator | Malaria (anticipated) | Individual / Community | No | Yes (primary) | No | CM, HCW, TP, CG | ●● |
| Anticipated access barriers at new touchpoints | Malaria (anticipated) | Individual / Health system | Yes | No | Yes | PM, TP, Policymaker | ●● |
| Vaccine-specific hesitancy in routine vaccination acceptors | COVID-19 | Individual / Community | Yes (Nasarawa FGD primary) | No | No | CM, HCW, PM | ●● |
| Perception of reciprocity: co-delivered support as signal of government care | COVID-19; Measles | Community / Interpersonal | Yes | Yes | No | CM, HCW | ●● |
| Dosing schedule preferences (single-dose preference) | COVID-19 | Individual | Yes (urban primary) | No | No | HCW, PM | ● |
| Education–conviction gap | COVID-19 | Individual | Yes | Yes | Yes | Policymaker | ● |
| Dosing schedule policy changes creating confusion | COVID-19 | Policy | Yes (urban) | No | No | PM | ● |
| Concerns about multiple injections / AEFI burden | Malaria (anticipated) | Individual | No | No | Yes | TP, Policymaker | ● |

***Participant group abbreviations:*** *CM = community member; CG = community gatekeeper/leader; HCW = healthcare worker; PM = program manager; TP = technical partner.*

*Geographic notes: Nasarawa = Nasarawa State (Lafia urban + Doma rural); Oyo = Oyo State (Ibadan North-West urban + Ibarapa East rural); FCT = Federal Capital Territory (Abuja);*

*Yes = theme raised in that location.*

*No = theme not raised in that location.*

** Breadth indicator reflects the combined reach of each theme across programs, geographic locations, and participant group types:*

*●●● High: reported across ≥2 programs or all 3 locations, and by ≥3 distinct participant group types*

*●● Medium: reported in 2 locations or by 2–3 participant group types*

*●	Limited: reported in 1 location or by 1–2 participant group types*

*Note: Breadth reflects the spread of evidence in this study, not an assertion about importance. Limited-breadth themes may carry significant analytical weight (e.g. education–conviction gap, raised only by policymakers in the FCT, is a theoretically important finding).*
